# Neurologist-Led Therapeutic Plasma Exchange for Neurologic Disorders: A Six-Year Institutional Experience

**DOI:** 10.64898/2026.12.07.26368503

**Authors:** Vani Thirumala, Priyanka Gurru, Kent T. Ellington

## Abstract

**Background:** Therapeutic plasma exchange (TPE, or plasmapheresis) is an effective treatment for various immune-mediated neurologic disorders, yet neurologists infrequently oversee TPE as part of routine neurologic care. The safety and feasibility of a neurologist-led TPE program have not been well described.

**Objective:** The aim of this cohort study is to describe a six-year institutional experience with a neurologist-led TPE program at two academic medical centers.

**Methods:** We reviewed adult patients who underwent TPE under direct neurology service supervision as inpatients at two affiliated academic medical centers between January 2019 and December 2024.

**Results:** A total of 54 patients treated with TPE were included in the study. The most common indications for TPE included myasthenia gravis, neuromyelitis optica spectrum disorder, autoimmune encephalitis, and multiple sclerosis. Most patients demonstrated partial or complete clinical recovery to baseline following treatment. Complications were uncommon, and most patients experienced no discharge delays related to plasmapheresis complications. Following treatment, most patients were discharged home, while a smaller number were transferred to acute rehabilitation or long-term care facilities/hospice.

**Conclusions:** This study demonstrates that therapeutic plasma exchange (TPE) can be safely managed by neurologists for patients with immune-mediated neurologic diseases. Integrating TPE into neurology practice may improve access to care and support the development of neurology-based expertise in this procedure. These findings support broader adoption of neurologist-led TPE programs.

**What is already known on this topic:** Plasmapheresis is frequently ordered by neurologists but rarely managed by them

**What this study adds:** Neurologists can safely and effectively manage plasmapheresis for their patients.

**How this study might affect research, practice or policy:** Neurology training programs should add this skill to their curriculum to expand use by neurologists.

## Introduction

Therapeutic plasma exchange (TPE), or plasmapheresis, removes plasma and replaces it with a substitute (typically albumin). By rapidly removing circulating autoantibodies, immune complexes, cryoglobulins, paraproteins, and other high-molecular-weight pathogenic factors, TPE has become a well-established therapy for multiple immune-mediated neurologic disorders, including myasthenia gravis, neuromyelitis optica spectrum disorder, autoimmune encephalitis, Guillain-Barré syndrome, chronic inflammatory demyelinating polyneuropathy, idiopathic inflammatory myopathies, stiff-person syndrome, and selected cases of multiple sclerosis. [1]

Despite its established role in neurology, TPE is rarely managed by neurologists. In 2018, only 1.6% of Medicare claims for TPE were submitted by neurologists, compared with 36.4% by nephrologists and 40.4% by pathologists. [2] As a result, published data describing neurologist-led TPE programs remain limited. This study reports our six-year institutional experience with a neurologist-led TPE program. The purpose of this study was to evaluate procedural characteristics, safety, and clinical outcomes to demonstrate that TPE can be safely managed by neurologists for patients with immune-mediated neurologic disorders.

## Methods/Statistics

### Standard Protocol Ethics Approvals, Registrations, and Patient Consents

The study was exempted from review by the Institutional Review Board of the University of Texas at Austin under 45 CFR 46.104 (4) Secondary research on data or specimens (no consent required) (IRB ID #STUDY00007736).

### Study Design

A review was conducted using electronic health records from Dell Seton Medical Center and Ascension Seton Medical Center Austin from January 2019 to December 2024.

Patients were identified using CPT procedure code 36514 for plasmapheresis. We identified 54 patients who underwent TPE under the supervision of the inpatient neurology team. All TPE procedures were performed by trained apheresis nursing staff using institutional TPE protocols, while patients remained under the clinical supervision of the inpatient neurology team. Neurologists were responsible for determining the indication for TPE, directing the treatment parameters, monitoring clinical response, and managing treatment-related complications in collaboration with the apheresis team.

Data collected included demographics (age, sex), dates of admission and discharge providing length of stay, diagnosis or indication for procedure, symptom at presentation, number of TPE treatments required, improvement of symptoms by discharge, complications of line placement, complications during the sessions of TPE, and discharge disposition. In this study, low fibrinogen was considered a fibrinogen level less than 100 mg/dL, at which point cryoprecipitate was given. Data were analyzed using descriptive statistics, including means, standard deviations, and proportions.

### Data Availability

Anonymized data from this study cannot be deposited in a public repository as data was collected under an IRB prohibiting sharing.

## Results

### Patient Characteristics

A total of 54 patients who underwent plasmapheresis under the supervision of the neurology service were included in the analysis. The mean age was 48.6 years (SD 17.4), with a median age of 50.5 years. The cohort was predominantly female, comprising 37 females and 17 males. The mean hospital length of stay was 15 days (SD 8.1), with a median of 12.5 days. Patients received a mean of 5 plasmapheresis sessions (SD 0.88), with a median of 5 sessions. The indications for plasmapheresis encompassed a broad range of neurologic diagnoses (see Table 1).

**Table 1.** Neurologic Indications for Plasmapheresis.

| **Neurologic Indication** | **Number of Patients (n)** | **Percentage (%)** |
|---|---|---|
| **Myasthenia gravis** | 14 | 25.93 |
| **Neuromyelitis optica** | 10 | 18.52 |
| **Multiple sclerosis** | 8 | 14.81 |
| **Autoimmune encephalitis** | 8 | 14.81 |
| **Acute inflammatory demyelinating polyneuropathy (AIDP)** | 5 | 9.26 |
| **Transverse myelitis** | 4 | 7.41 |
| **MOG antibody-associated disease (MOGAD)** | 2 | 3.70 |
| **Optic neuritis** | 1 | 1.85 |
| **Stiff-person syndrome** | 1 | 1.85 |
| **Lupus vasculitis** | 1 | 1.85 |

### Response to Plasmapheresis

Most patients demonstrated a partial response to plasmapheresis (38 patients, 70.4%), while 8 patients (14.8%) achieved complete return to baseline. A small proportion had no improvement (3 patients, 5.5%). Two patients (3.7%) were asymptomatic at baseline, and outcomes were unclear in 2 patients (3.7%). Treatment was discontinued in one patient (1.9%) due to transition to hospice.

### Complications

#### Line Insertion

The majority of patients experienced no complications related to line insertion for plasmapheresis (53 patients, 98.1%). One patient (1.9%) developed pain and minor bleeding at the catheter insertion site.

#### Plasmapheresis

Complications related to plasmapheresis were uncommon overall, with the vast majority of treatment sessions completed without clinically significant adverse events. The first three sessions for all patients were reviewed. Hypotension occurred in 2 patients, bleeding characterized by hematemesis and blood-tinged sputum occurred in 1 patient, and 1 patient experienced a technical issue resulting in incomplete plasma exchange without clinical consequence. One patient discontinued treatment prior to the third session after it was determined there had been no prior improvement with IVIG. Low fibrinogen levels, an expected effect of plasmapheresis, were observed in several patients throughout treatment but were not associated with adverse clinical outcomes, and thus not characterized as complications.

#### Length of Stay and Discharge after TPE

Delays in hospital discharge were relatively uncommon. Forty-two patients (77.8%) experienced no discharge delay. Among the 12 patients (22.2%) who experienced prolonged hospitalization, 2 patients (3.7%) had delays related to low fibrinogen levels that necessitated postponement of TPE. Other TPE-related causes included delayed catheter placement (1 patient, 1.9%) and the need for additional TPE sessions due to persistent debilitating symptoms (1 patient, 1.9%). The remaining 8 patients (14.8%) experienced delays due to complications unrelated to TPE. Patients were discharged primarily to home, including those with home health or outpatient therapy services (77.4%). A smaller proportion was discharged to inpatient or acute rehabilitation (13.2%), followed by long-term acute care facilities (5.7%). Few patients were discharged to a skilled nursing facility (1.9%) or hospice (1.9%).

## Discussion

In this six-year study of 54 patients across two academic medical centers, neurologist-supervised TPE was associated with clinical improvement in most patients and a low frequency of clinically significant treatment-related complications. Most patients experienced no TPE-related discharge delays, and the majority were discharged home. These findings support the feasibility of incorporating TPE into neurologist-directed inpatient care.

Current published data regarding neurology-directed TPE remains limited. Fu et al. described a neurology-based TPE service for semi-critical patients in a non-acute setting, reporting 245 procedures in 55 patients. This study demonstrated that TPE could be performed safely with predictable complications while reducing reliance on critical care resources. [3] More recently, Layegh et al. described a neurology-led ambulatory TPE service established at the Wessex Neuroscience Centre, reporting high patient satisfaction and supporting the feasibility of incorporating TPE into a dedicated neurology service. [4] Together, these studies demonstrate the feasibility of incorporating TPE into neurology-directed care across different clinical settings. Our study extends this literature by describing a neurologist-supervised inpatient TPE model across two academic medical centers.

### Demographics

Our cohort demographics and distribution of indications align with published literature on TPE for neurologic conditions. The predominance of female patients (68.5%) may reflect the overall epidemiology of immune-mediated neurologic conditions, which typically disproportionately affect women. [5] Myasthenia gravis was the most common indication (25.9%) which is consistent with TPE’s established role in the management of myasthenic crisis as a bridge to longer-term immunotherapy. [6]

### Complications

The complication rates observed in our cohort were comparable to those reported in published TPE series and registries. Central venous catheter placement carries inherent risks such as hemorrhage, infection, arterial puncture, and pneumothorax. [7] In our cohort, one patient (1.9%) experienced a vascular-access complication. Among 162 TPE sessions reviewed, TPE-related complications occurred in 5 sessions across 4 patients (3.1% of sessions). Large multinational registry data report mild to moderate complication rates of 5.4% and severe complications in 0.4% of all procedures. [7] One study reported registry data of over 20,000 procedures in Sweden and the reported overall complication rate was 4.3%. [8]

### Fibrinogen Depletion

One common finding in our cohort was an expected decrease in fibrinogen levels following TPE. At our institution, albumin is primarily used as the replacement fluid. Albumin replacement results in removal of plasma coagulation factors, with fibrinogen often showing a slower recovery than other coagulation factors. [9] When multiple treatments are done in a week, the depletion is more pronounced and may take several days for spontaneous recovery. [9] At our institution, cryoprecipitate is administered when fibrinogen levels fall below 100 mg/dL to mitigate bleeding risk. No clinically significant bleeding events were attributed to hypofibrinogenemia.

### Clinical Outcomes

Our cohort had an overall response rate (complete or partial improvement) of 85.2% with 38 patients (70.4%) demonstrating partial improvement and 8 patients (14.8%) achieving complete return to baseline. Our findings do not lend themselves to comparison with TPE overseen by other specialists, but these outcomes are consistent with the well-established efficacy of TPE for immune-mediated neurologic diseases and further support the feasibility of a neurologist-led model. Furthermore, most patients in this cohort completed the treatment course and were discharged home, suggesting favorable short-term functional outcomes. These findings, along with the low complication rates of the procedure itself, demonstrate that neurologist-led TPE can be incorporated into more routine inpatient care while achieving promising outcomes.

### Limitations

This study has limitations that are inherent to a retrospective study design. Data collection occurred at two teaching hospitals staffed by members of our department, which may limit the generalizability of the findings to community settings or centers with different patient populations. Additionally, without a comparison group, we cannot make a direct analysis of outcomes relative to TPE managed by other specialties, though our outcomes compared well to earlier published series. [7,8] Finally, this study did not utilize standardized outcome measures such as disease-specific scales and did not have long-term outcome data beyond patient discharge.

### Future Directions

Future studies should evaluate the clinical outcomes and safety metrics of neurologist-led TPE programs. Additional research is needed to establish standardized training pathways for neurologists, including defining procedural experience requirements for hospital credentialing and privileging. The development of TPE registries focused on neurologic indications could further support quality improvement efforts and generate data to inform best practices. [10] Incorporation of TPE management into the neurology service has enhanced trainee education and familiarity with the process. Given the importance of TPE in the management of several acute neurologic disorders, greater involvement of neurologists in its use may improve access to treatment and overall outcomes while allowing care to remain within the neurology service.

## Conclusions

This study demonstrates that neurologists can safely direct and manage therapeutic plasma exchange for patients with immune-mediated neurologic diseases. While TPE has traditionally been administered by other specialties, our findings suggest that a neurologist-led model is both feasible and safe when supported by appropriate training and institutional support. Integrating TPE into neurology practice may provide an opportunity to improve access to treatment while maintaining continuity of neurologic care.

### Take-Home Points

- In this six-year review of 54 patients, therapeutic plasma exchange was safely managed by neurologists in patients with immune-mediated neurologic disorders.
- Most patients experienced partial or complete clinical improvement, with few treatment-related complications.
- Procedure-related complications were uncommon and expected low fibrinogen levels were managed without clinically significant bleeding.
- Neurologist-led TPE programs are a feasible approach that can expand procedural expertise within neurology while maintaining continuity of patient care.

## Notes

### Competing Interest Statement

The authors have declared no competing interest.

### Author Declarations

The IRB of The University of Texas at Austin waived ethical approval for this work.

### Summary of Updates

The Ethics section was clarified with the complete name of the IRB.

## References

1. Connelly-Smith L, Alquist CR, Aqui NA, Hofmann JC, Klingel R, Onwuemene OA, Patriquin CJ, Pham HP, Sanchez AP, Schneiderman J, Witt V, Zantek ND, Dunbar NM. Guidelines on the Use of Therapeutic Apheresis in Clinical Practice - Evidence-Based Approach from the Writing Committee of the American Society for Apheresis: The Ninth Special Issue. J Clin Apher. 2023 Apr;38(2):77–278. doi: 10.1002/jca.22043. PMID: 37017433.

2. Centers for Medicare & Medicaid Services. Physician/Supplier Procedure Summary. 2019. Accessed May 3, 2026. https://data.cms.gov/summary-statistics-on-use-and-payments/physiciansupplier-procedure-summary

3. Fu KS, Wong PY, Hiew FL. Therapeutic plasma exchange (TPE) for semi-critical neurology presentations in a non-acute neurology set-up: clinical practice and challenges. BMJ Neurol Open. 2020;2(1):e000020. doi:10.1136/bmjno-2019-000020.

4. Layegh M, Varghese A, Yudina A, Pinto A, Osman C. Transforming care: Patient insights on neurology-led peripheral plasma exchange service. Transfus Apher Sci. 2025;64(3):104121. doi:10.1016/j.transci.2025.104121.

5. Gold SM, Willing A, Leypoldt F, Paul F, Friese MA. Sex differences in autoimmune disorders of the central nervous system. Semin Immunopathol. 2019;41(2):177–188. doi:10.1007/s00281-018-0723-8

6. Jacob S, Mazibrada G, Irani SR, Jacob A, Yudina A. The Role of Plasma Exchange in the Treatment of Refractory Autoimmune Neurological Diseases: a Narrative Review. J Neuroimmune Pharmacol. 2021;16(4):806–817. doi:10.1007/s11481-021-10004-9

7. Mörtzell Henriksson M, Newman E, Witt V, et al. Adverse events in apheresis: An update of the WAA registry data. Transfus Apher Sci. 2016;54(1):2–15. DOI: 10.1016/j.transci.2016.01.003

8. Norda R, Stegmayr BG; Swedish Apheresis Group. Therapeutic apheresis in Sweden: update of epidemiology and adverse events. Transfus Apher Sci. 2003;29(2):159–166. doi:10.1016/S1473-0502(03)00121-6

9. Kaplan A. Complications of apheresis. Semin Dial. 2012;25(2):152–158. doi:10.1111/j.1525-139X.2011.01026.x.

10. Stegmayr B, Newman E, Witt V, Derfler K, Leitner G, Eloot S, et al. Using the World Apheresis Association Registry Helps to Improve the Treatment Quality of Therapeutic Apheresis. Transfus Med Hemother. 2021;48(4):234–239. doi:10.1159/000513123.

